# A scalable pipeline for extracting structured phenotype metadata using large language models with few-shot prompting

**DOI:** 10.64898/2026.11.05.26367376

**Authors:** Michael Murray, Yuk-Lam Ho, Junghoon Chae, David Heise, Jacqueline Honerlaw, Monika Maripuri, Kelly Cho

## Abstract

The collection of EHR phenotypes requires time and effort prohibitive to large-scale efforts. We propose an automated pipeline to collect structured phenotype metadata from printed articles at scale. Our multistep process uses a keyword search, a classification module, LLMs for structured data extraction, and concludes with manual review. We tested both the classification module and LLM stage. First, we labeled papers as containing a phenotype or not and used these labels to determine a predictive score cutoff for the classification module. To test the LLMs, we had subject matter experts extract phenotypes from papers and prompted LLMs to extract phenotypes from the same article. We compared the models’ output to the SMEs’ phenotypes in terms of accuracy. We show that our workflow is sufficiently fast and scalable to collect large amounts of computable phenotypes.

## Introduction

Computable phenotypes are important resources for electronic health records (EHR) based observational health research. While multiple phenotype libraries have been established to catalog definitions, many curated phenotypes exist only within published literature and can be difficult to find when searching through a large corpus. Collecting this data within prescribed metadata standards improves discoverability and reproducibility, but manual entry into phenotype libraries is massively time consuming. Artificial intelligence (AI) based methods have the potential to perform structured data extractions that are too complex for traditional natural language processing (NLP) approaches, making them a promising tool for large scale extraction of structured data, such as phenotypes.

Prior efforts have used Large-Language Models (LLMs) for data extraction from scientific publications. The Clinical Phenotype Knowledgebase (CliPheKB) tool focuses on identifying papers with phenotypes and presenting users with a relevant snippet based on search terms.^1^ Other teams have attempted text extraction using LLMs, with varying degrees of accuracy and high-cost barriers to effectively scaling their approaches. However, there have been no published efforts to extract structured computable phenotype metadata from biomedical literature at scale thus far.

Publications describing phenotyping in EHR data have risen dramatically in recent years, with over 65,000 entries in PubMed matching these terms as of 2026. Before extracting phenotype metadata, a key challenge is efficiently identifying and directing attention on only those sources which contain complete phenotypes. We propose a pipeline to collect structured phenotype metadata from PubMed, that is both efficient and scalable with manageable cost, to enable scalable library expansion. This pipeline attempts to address the challenges of phenotype extraction without fine-tuning of the LLM. Each step of the proposed pipeline filters the corpus, before sending the enriched set to the next, more resource-intensive stage, enabling extraction of phenotypes from the PubMed repository at scale.

## Methods

The Centralized Interactive Phenomics Resource (CIPHER) is a public phenotype library developed by the US Department of Veterans Affairs (VA) in partnership with Oak Ridge National Laboratory (ORNL).^2^ CIPHER started as an internal resource for the VA Million Veteran Program and launched a public-facing website to make this resource available to all researchers.^3^ These phenotypes are catalogued using the CIPHER Metadata Standard, a collection of fields developed to standardize the information necessary to ensure reproducibility across research environments and populations.^4^ When discussing a “complete phenotype,” we mean a computable phenotype fulfilling the minimum required fields of this standard.

We tested this pipeline by beginning with articles in PubMed published from November 2024 through April 2025 that may contain computable phenotypes using the following keyword filter: one of EHR, EMR, or EHR Data and one of Health Records, Phenotype, Phenomics, or Phenotyping. We assessed these articles using a classification module (CM) to predict probabilities for these papers containing phenotypes.^5^ The CM was developed using BioBERT model and validated against 782 articles containing complete phenotype metadata by subject matter experts (SMEs). We further reviewed 368 articles from PubMed to determine an optimal threshold for identifying articles with complete phenotype metadata. The CM is computationally inexpensive compared to an LLM. Reducing the number of articles with this initial filter allows us to focus the more resource intensive LLM-based extraction process only on the papers most likely to contain complete phenotypes.

32 articles with predicted probabilities above the threshold were then included in prompts to LLMs to test phenotype metadata extraction. To determine the best implementation of the LLM portion of the pipeline, we tested two models, OpenAI’s ChatGPT 5 (“GPT-5”) and Google’s Gemini 2.5 Pro (“Gemini”) and compared the quality of their returned phenotypes. These models were selected due to their prominence in literature, general use case, and quality of output during initial testing and evaluation. They were both released in 2025 and have similar capabilities. Two open-source models, LLaMa 3 and Mistral, were also used for comparison, but did not perform well enough in early testing to warrant further assessment.

We used a few-shot prompting approach with both models. We first prompted the models with a description of the fields in the CIPHER metadata standard, then provided an example phenotype, and finally sent the article text with instructions to return any identified phenotypes. Paper texts were programmatically extracted from PDFs and sent to the models through their respective APIs. Supplementary materials of the article were included in the prompt where SMEs decided they were necessary.

After the papers had been assessed by the LLMs, SMEs compared their output to the manually extracted phenotypes, grading both the phenotypes overall and the individual fields. The possible scores were “Correct”, “Incorrect”, “Missing”, “Hallucination”, “Partial”, and “Correct, Not Extracted by Reviewer”. Individual fields were not graded in cases where the phenotype was incorrect, missing, or hallucinated overall. Both overall results and individual fields could receive multiple scores in cases where the reviewer decided that was appropriate. For instance, a reviewer could mark that the content of a returned phenotype was hallucinated by the LLM and that phenotype was only partially complete. The multiple score strategy allowed us to better capture the output of these models more accurately than if reviewers were forced to pick a single score. 43 articles that were determined not to contain phenotypes were also assessed as a negative control. Finally, the pipelines based on these LLMs were also evaluated in terms of time and cost savings.

## Results

Evaluating 781 papers labeled by SMEs, we found that a predictive probability cutoff of 0.759 would achieve 90% PPV and 90% NPV (Figure 1). Overall phenotype extraction and field specific accuracy is summarized in Table 1. Both models correctly identified roughly half of phenotypes identified by SMEs (53.6% GPT-5, 52.7% Gemini), as well as several not extracted by the SMEs. In terms of per-field accuracy, Gemini and GPT-5 performed similarly, with roughly equivalent scores for overall accuracy, structured field accuracy, and unstructured field accuracy.

**Table 1.** Scores for GPT-5 and Gemini performance. Totals above 100% indicate phenotypes graded as belonging to two categories.

| **Phenotype Extraction** | **GPT-5** | **Gemini** |
|---|---|---|
| LLM captured full phenotype found by SME (n=110) | 53.6% | 52.7% |
| Phenotype not found | 58.2% | 56.4% |
| Phenotype incomplete | 8.2% | 5.5% |
| Phenotype incorrect | 9.1% | 5.5% |
| Hallucinated phenotypes | 5 | 2 |
| Correct phenotypes not extracted by SMEs | 19 | 19 |
| Journal articles (n=32) with zero correct phenotypes returned | 3 | 1 |
| Average phenotypes found per article | 61.5% | 70.1% |
| Field accuracy in correct phenotypes | 72.3% | 72.9% |
| Structured field accuracy | 70.9% | 70.8% |
| Unstructured field accuracy | 80.2% | 82.7% |

**Figure 1.**
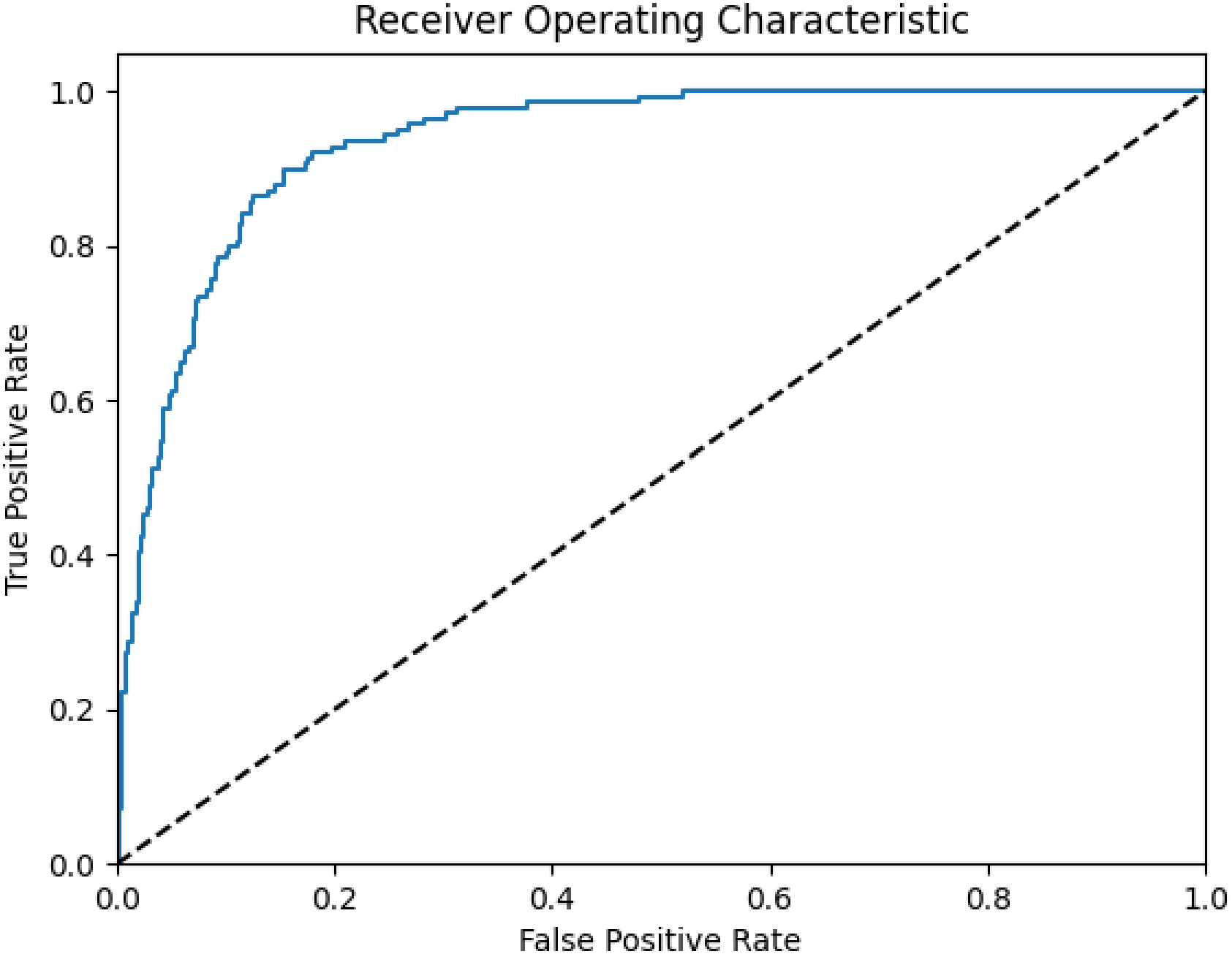
Receiver Operating Characteristic curve for classification module

The diagram shown in Figure 2 provides the summary of comparison results between the proposed LLM-assisted pipeline and manual review process. The pipeline showed improvements in terms of reducing human effort required to extract phenotypes, as well as a general time savings. SMEs typically took 3-5 minutes to determine whether a paper contained a phenotype and 20-25 minutes to extract phenotypes from a paper manually (Figure 2). For our pipeline, the CM took roughly one minute per paper, while the LLMs required roughly two minutes to extract the phenotypes. These steps can also be parallelized to accelerate the process. The extracted phenotypes require 10-12 minutes for SME verification before being published to CIPHER.

**Figure 2.**
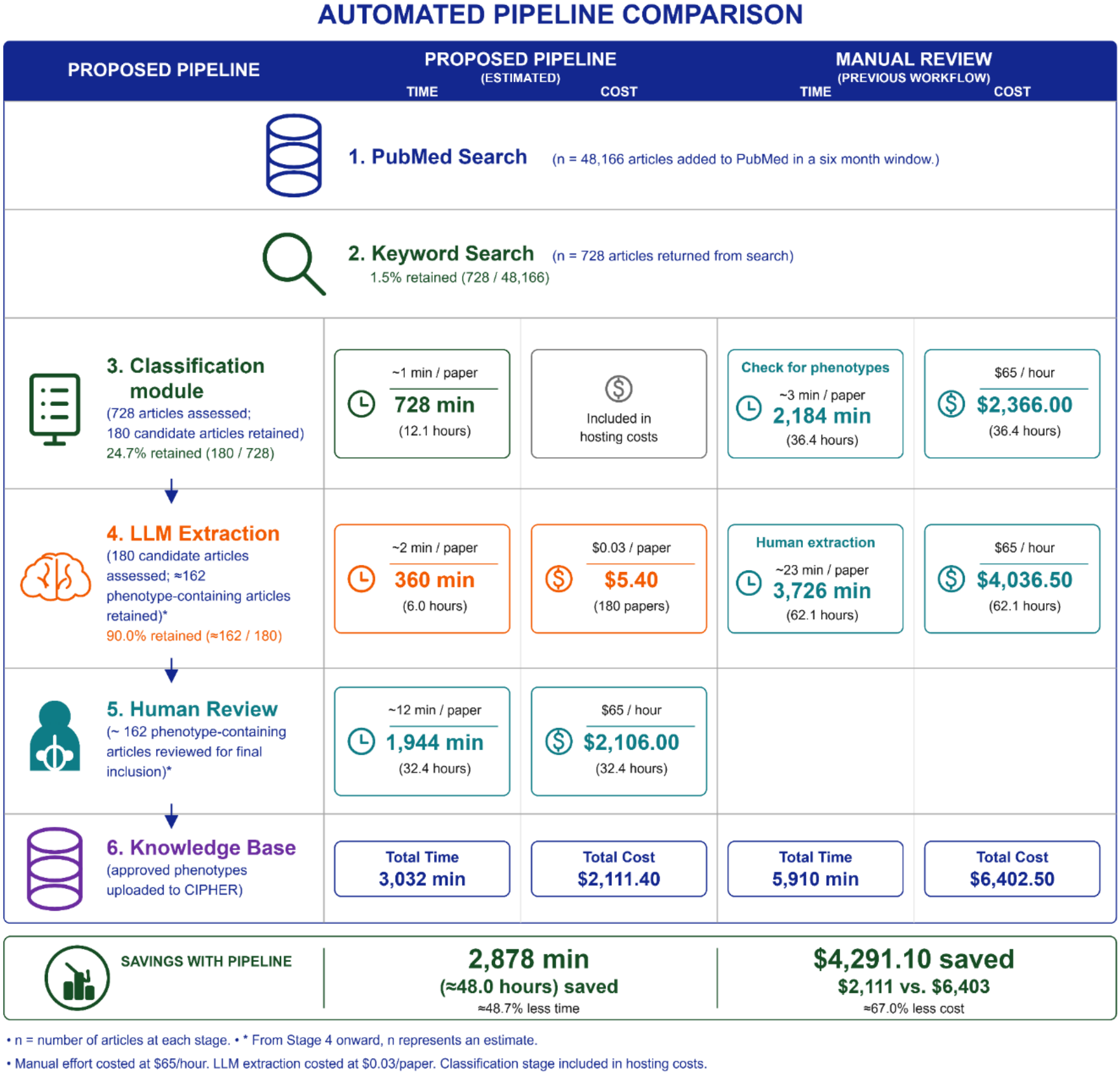
Time and cost of automated pipeline compared to manual process.

The cost of running our pipeline was low enough to move forward. The expense of hosting the CM is included within the general hosting for the CIPHER website and does not represent a new cost. We saw an average cost of $0.04 per paper with GPT-5 and $0.03 per paper with Gemini. As the token costs for both were the same, this represents GPT-5 tending to return more output. In either case, given an estimated 16,000 papers in PubMed likely to reach that phase of the pipeline, we could likely assess the entire PubMed corpus with this pipeline for under $1000 (Table 2). The cost of the pipeline over a six-month period is estimated to be 67% less expensive than a manual process, when compared to time estimates for SMEs earning $65 per hour.

**Table 2.** Time and cost estimates for pipeline.

| Papers published 11/2024 through 4/2025 | 48,166 |  |
|---|---|---|
| Papers containing keywords, 11/24-4/25 | 728 |  |
| Keyword papers passing CM, 11/24-4/25 | 180 |  |
| Papers containing keywords in PubMed | 67,855 |  |
| Expected papers to pass CM ever | 16,760 |  |
| LLM time per paper | GPT-5 | Gemini |
|  | 141s | 122s |
| LLM cost per paper | \$0.04 | \$0.03 |
| LLM cost for likely papers | \$670.40 | \$502.80 |

For the negative control, both models attempted to return phenotypes for all papers. The majority of these were incomplete. The complete phenotypes all contained elements for “Additional Algorithm Components” that did not satisfy the criteria of the field, which is intended to capture the use of medical vocabularies not explicitly listed in the prompt. In these cases, the LLMs attempted to reach completeness by adding vague, non-computable criteria to this field, such as chart review guidelines. The misuse of this field is solved by a whitelist of vocabularies. By verifying this field against a comprehensive list of vocabularies after the prompt, we rejected responses that contain no valid code sets. When using this method, we saw no complete phenotypes in the negative control set.

## Discussion

Our proposed pipeline is a viable solution to capturing recent and historical phenotypes. It is efficient in three key aspects: it includes preprocessing the literature corpus to create a focused, enriched data set for efficient boosting and high yield output; it extracts phenotypes in a short period of time, with the ability to be scaled up with greater resources; and it optimizes human effort required to collect a single phenotype. This pipeline is also straightforward, requiring low maintenance costs and no fine-tuning or extended software development time. Given the wide variation in how phenotypes are reported in the literature, fine-tuning in this context would require a vast amount of training data and significant computational power.^6^

While our pipeline provided promising results, it also misses many phenotypes, particularly for the false negative cases returned by the CM. We saw a 27% false negative rate for the CM in our trial set. The false negative rate for the LLM was even higher (~40%) in terms of individual phenotypes rather than articles. Most papers containing a complete phenotype contained more than one, with an average of nearly four complete phenotypes per paper in our sample. GPT-5 and Gemini found an average 61.5% and 70.1% of phenotypes per article, respectively. GPT-5 missed all phenotypes in three articles, Gemini missed all phenotypes in one article (Figure 3). This indicates that SME review of articles containing true phenotypes will be sufficient to capture the majority of phenotypes missed by the LLMs. In this case, SME review adds no additional cost, since it is required to catch hallucinations or erroneous phenotypes.

**Figure 3.**
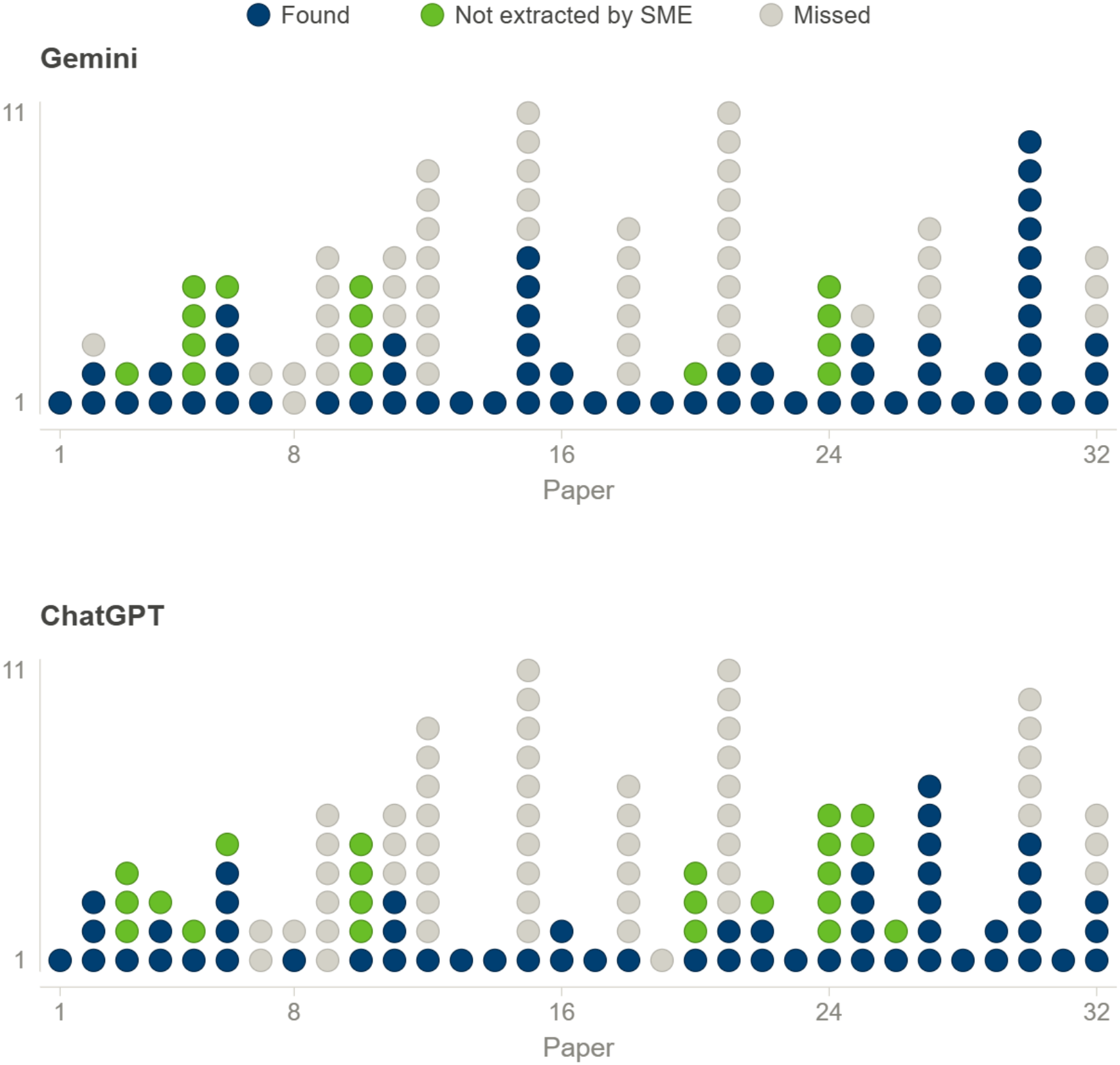
Occurrence of complete phenotypes in target articles.

The trend of many phenotypes per article contributes to instances where the LLM extracts more phenotypes than the SMEs. For instance, Deng et al. evaluated multiple definitions of lupus nephritis, eventually recommending a single phenotype.^7^ The SME extracted only the recommended definition, while LLMs extracted many or all of those discussed. In these cases, LLMs extracting phenotypes not found in the SME set do not necessarily indicate these models exceeding the accuracy of human reviewers.

There are some technical hurdles to overcome. Currently, acquiring the PDFs of recent articles that pass the CM is a manual process, as newer articles are not available for programmatic download. We are able to access those in PubMed Central, which contains a sufficient corpus for further development and will greatly expand the CIPHER catalog. A small set of articles in our test set did not include descriptions of phenotype metadata in the main text but were provided in supplementary materials instead (7 of 32). However, including all supplementary materials in the pipeline would significantly increase the cost of running the pipeline. An automated process for determining which articles need to have supplemental materials included would be valuable to further improve this pipeline. We are able to store previously assessed PMIDs, allowing us to potentially reassess them as the pipeline evolves, capturing phenotypes from false negatives.

Another limitation for this pipeline is the scarcity and incomplete reporting of phenotype metadata content in literature. Few papers contain sufficient information to make the phenotype truly reproducible, as described in previous research. In one three-month period, only 56% of papers identified as containing the description of a computable phenotype actually contained sufficient metadata.^8^ The ones most likely to contain all required fields are often phenotyping studies. Adoption of standardized requirements for phenotype reporting would, in addition to improving reproducibility in general, improve the occurrence of computable phenotypes within articles. Consistent publication of reproducible phenotypes would increase the reproducibility of the research in which they were applied. Additionally, in conjunction with phenotype libraries like CIPHER, phenotypes would be more discoverable, allowing EHR researchers to find existing approaches when preparing their own work.

Our proposed pipeline can identify valuable computable phenotypes within the text of journal articles. The primary benefit is to make the phenotypes more browsable and discoverable for EHR data users in the process of selecting a phenotype for a study. However, it also allows for streamlined integration of phenotype data into other research products, such as automated phenotyping workflows or phenomics analysis. By applying our pipeline to the PubMed corpus, we can expand CIPHER’s catalog across all clinical domains, improving its value for incorporation into big data workflows.

## Data Availability

All data produced in the present study are available upon reasonable request to the authors

